# From Diagnosis to Supportive Care: A National Study of Symptom Burden, Unmet Needs, and Quality of Life among those Diagnosed with Idiopathic Pulmonary Fibrosis

**DOI:** 10.64898/2026.12.23.26371169

**Authors:** Carita Bramhill, Anne-Marie Russell, Anne-Marie Brady

## Abstract

**Background:** Idiopathic pulmonary fibrosis (IPF) is a chronic, progressive interstitial lung disease associated with a significant symptom burden, impaired quality of life (QoL), and diverse healthcare needs. Despite advances in pharmacological treatment, people living with IPF continue to experience unmet physical, psychological and social needs. This study explored symptom burden, unmet needs, and quality of life among people living with IPF in Ireland and identified barriers and facilitators to healthcare access.

**Methods:** The qualitative phase of a sequential mixed-methods study (*N* = 237) involved interviews with twenty participants living with IPF recruited from five specialist interstitial lung disease hospitals across Ireland. Integrated maximum variation sampling was used to capture diverse experiences across the disease trajectory. Data were analysed using reflexive thematic analysis and interpreted using Levesque’s Healthcare Access Framework.

**Results:** Participants reported unmet physical, psychological, and social needs. Prolonged diagnostic journeys and limited IPF awareness hindered timely access to specialist referral and treatment. Significant symptom burden, psychological distress, social isolation and loss of independence were reported, along with inadequate Information on disease progression, oxygen therapy, palliative care, and support services. Barriers to healthcare access included geographical inequalities, financial costs, and limited pulmonary rehabilitation and psychological support, fragmented primary care, and inadequate signposting to patient support organisations.

People with IPF experience significant unmet needs that extend beyond clinical management. Earlier supports, improved information, equitable access to specialist and community services, and greater psychological and social support are needed. Integrated multidisciplinary, biopsychosocial models incorporating telehealth, pulmonary rehabilitation, and peer support may improve healthcare access and quality of life.

## 1 Introduction

Idiopathic pulmonary fibrosis (IPF) is a chronic, progressive fibrotic lung disease characterised by irreversible scarring of the lungs, impaired gas exchange, declining pulmonary function, and reduced quality of life (QoL) (1–4). Despite advances in treatment, IPF remains associated with a poor prognosis, with a median survival of 3–5 years following diagnosis if untreated (5). The disease primarily affects older adults, particularly men and those with a history of smoking, and its incidence is increasing worldwide (6–8). However, IPF can develop in non-smokers, driven by factors such as genetic susceptibility, aging, and environmental exposures (9). Disease progression is variable, ranging from gradual decline to acute exacerbations associated with high mortality (10–12).

People living with IPF experience a significant symptom burden, including breathlessness, cough, fatigue, reduced appetite, anxiety, and depression, all of which negatively impact physical functioning, social participation, and overall QoL (13–16).

Although antifibrotic therapies such as pirfenidone and nintedanib can slow disease progression, they do not cure IPF and have limited effects on QoL (15, 17). Delays in diagnosis remain common due to the non-specific nature of symptoms, often resulting in delayed treatment and access to supportive care (18–20). Assessment of health-related quality of life (HRQoL) provides insight into disease burden and supports healthcare planning. Therefore, optimal IPF management requires a holistic, patient-centred approach that addresses both clinical outcomes and QoL (21–23).

Patients’ needs encompass physical, psychological, social, and healthcare domains, all of which can influence health outcomes and QoL (24). Although there is no universally accepted definition of unmet needs in patient-reported research, the term generally refers to gaps in access to appropriate healthcare and support services (25). Identifying patients’ perceived support needs can reveal deficiencies in care and guide the planning and delivery of services for people living with IPF (19). Improving access to healthcare, particularly for older adults, is essential to ensuring comprehensive, person-centred care that is available without financial hardship (26). Timely access to healthcare services has been associated with improved well-being, enhanced quality of life, and better health outcomes (27).

Despite the increasing prevalence of IPF, substantial gaps in supportive and holistic care remain, and the condition continues to be underrepresented in the literature (20, 28, 29). Consequently, understanding the factors that influence healthcare access for individuals with IPF is critical for informing patient-centred care pathways, equitable healthcare policies, and healthcare service planning in response to the growing burden of IPF internationally (19, 30–32). This study aimed to explore the symptom burden, unmet needs, and quality of life of individuals living with IPF in Ireland and to inform ongoing service development and policy.

## 2 Methods

### 2.1 Conceptual Framework

Levesque’s Healthcare Access Framework (33) provided the theoretical foundation for this study, supporting the exploration of healthcare access among people living with IPF (Fig 1). The framework conceptualises access as a complex interaction between healthcare systems and individuals, identifying five dimensions of accessibility within the healthcare supply dimension: *approachability, acceptability, affordability, appropriateness, and availability and accommodation* (33). These dimensions are coupled with five corresponding abilities that represent the demand side of healthcare access: *the ability to perceive the need for care, to seek healthcare, to reach healthcare services, to pay for healthcare, and to engage with healthcare* (33). Levesque’s framework (33) is especially relevant for individuals with IPF, who often navigate complex healthcare systems across acute and primary care settings. Care needs for those with IPF involves repeated hospitalisations, diagnostic investigations, specialist outpatient consultations, and access to primary care and community based supportive care. Additionally, the framework considers both the supply side of healthcare supports and services and the dynamic interplay with patients’ capacity to access and engage with healthcare (demand). The framework serves as a comprehensive lens though which to explore the barriers and facilitators to healthcare access. In addition, it has been widely used in varying contexts and populations across healthcare services signalling its applicability and relevance for investigating healthcare access in an IPF population.

**Figure 1.**
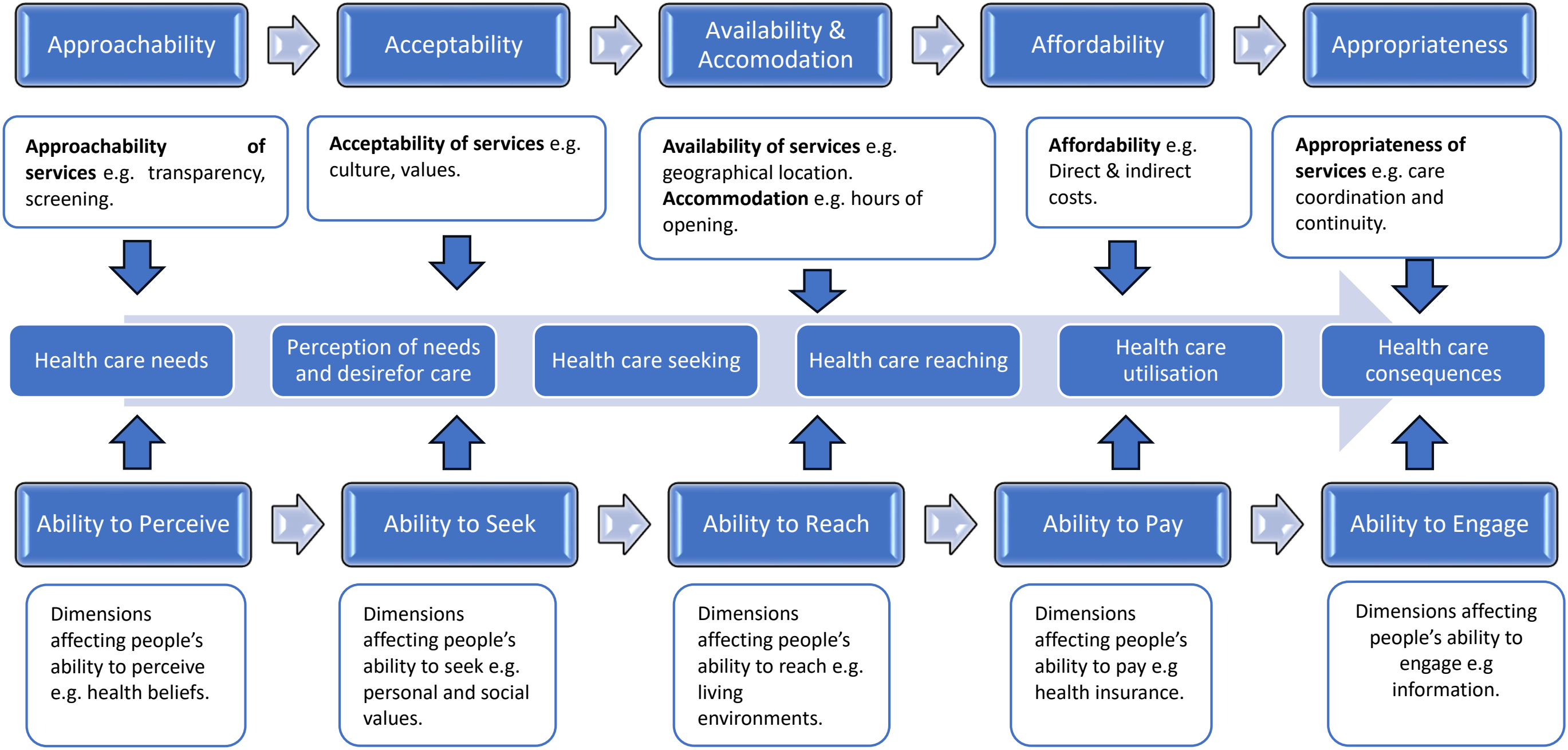
Adapted Levesque Healthcare Access Framework (2013)

### 2.2 Study Design

This qualitative study of twenty participants diagnosed with idiopathic pulmonary fibrosis (IPF) formed the second phase of a sequential mixed-methods study. Phase one comprised a quantitative survey of patients with IPF across five specialist interstitial lung disease (ILD) hospitals in Ireland (*N* = 237). The present paper reports exclusively on the qualitative findings from phase two of the larger mixed-methods study, utilising an integrated sample (*n* = 20) drawn from the phase one cohort. Qualitative semi-structured interviews enabled the collection of rich, contextual data, providing in-depth insights into the unique experiences of people living with IPF and a comprehensive understanding of the factors influencing their access to healthcare services. This sequential approach complimented earlier quantitative findings by exploring participant’s perspectives in greater depth, providing a comprehensive understanding of the phenomena of interest. To enhance methodological transparency and reporting rigour, this study adhered to the Standards for Reporting Qualitative Research (SRQR).

### 2.3 Study participants and recruitment

As part of a larger mixed-methods study, participants diagnosed with idiopathic pulmonary fibrosis (IPF) for more than three months were initially recruited from respiratory outpatient departments across five nationally representative specialist interstitial lung disease hospitals from an earlier quantitative phase (*N* = 237) investigating their unmet needs. From the quantitative cohort (phase one), an integrated subset of participants (*n* = 20) was recruited to participate in semi-structured interviews (phase two) exploring their contextual experiences. A purposive maximum variation sampling strategy, stratified across eight clinical and sociodemographic variables, was used to ensure that the five paired domains of the Levesque framework (33) were comprehensively populated and conceptually saturated across diverse patient profiles. Variables that demonstrated statistical significance in the quantitative phase (phase one) included age, gender, time since diagnosis, antifibrotic medication use, oxygen therapy use, insurance status, residence, and living arrangements were selected to guide qualitative sampling and inform the phase two interview guide, enabling a deeper exploration of the phenomenon of interest (Table 1). Potential participants from phase one who met these criteria (Table 1) and consented to a follow-up were invited to compete a phase two semi-structured interview. interview. All participants had a confirmed diagnosis of IPF made at a specialist ILD centre. It was not always possible to maximise variation due to participant availability, or disease progression rendering individuals too unwell to participate in the later phase two qualitative interviews. Adopting a maximum variation sampling approach enabled the collection of rich data capturing deep insights into the unmet needs of people with IPF, as well as the barriers and facilitators to healthcare access.

**Table 1.** Maximum Variation Sampling Stratification.

| **Variable** | **Variations** |
|---|---|
| Age group | 50-59 years, 60-69 years, 70-79 years, 80-90 years |
| Gender | Female or Male |
| Time since diagnosis | Less than 1 year, 1-2 years, 3-4years, >5 years |
| Anti-fibrotic medication | Yes or no |
| Oxygen use | Yes or no |
| Insurance status | Private health insurance and/or medical card |
| Residence | Urban/Rural |
| Living arrangements | Living alone or living with others |

### 2.4 Data Collection

The interview guide was developed iteratively using multiple sources of evidence, including feedback from patient and public involvement (PPI), findings from phase one (quantitative phase), and the Levesque healthcare access framework (33). Interviews were conducted between February 2024 and April 2024. Interviews were audio-recorded and conducted in one of the five hospital settings (*n* = 10) or online (*n* = 10) depending on patient preferences with a mean duration of 55 minutes. Interviews were verified for accuracy against the original recordings. Written informed consent was obtained prior to interviews taking place. Key areas identified for further exploration in the semi-structured interviews included barriers and facilitators to healthcare access, information needs, symptom burden, diagnostic experiences, referral pathways, and access to supportive services such as palliative care, counselling, and pulmonary rehabilitation (Table 2).

**Table 2.** Semi-Structured Interview Questions.

| **Topic** | **Lead Question** |
|---|---|
| **Main Interview question:** | Can you tell me about your experience of living with IPF? |
| **Diagnosis:** | Can you tell me about your journey to an IPF diagnosis? |
| **Living with IPF:** | How does having IPF affect you day to day? |
| **Information sources:** | Can you tell me about the types of information you believe should be provided to those with IPF? |
| **Health care system:** | Can you describe how the hospital could support you with your IPF? |
| **Healthcare supports:** | What kinds of supports do you think are required for those with IPF? |
| **Decision Making:** | Can you tell me about how you are involved in your care? |

### 2.5 Data Analysis

Braun and Clarkes reflexive thematic analysis (TA) (34) using their six-phase approach, was used in this study due to its flexible and transparent approach to qualitative analysis. Interview transcripts were imported into NVivo (Version 14; Lumivero, Denver, CO, USA), a qualitative data analysis software program used to organise, code, and manage the dataset. Analysis combined both inductive and deductive coding to facilitate the inclusion of both expected and novel insights generated from participant interviews. Deductive analysis was supported by the Levesque Healthcare Access Framework (33), using the framework’s predefined domains to systematically code, organise, and interpret the data. To enhance dependability and analytical rigour and minimise interpreter bias, two researchers (CB and A-MB) first independently coded an initial 20% subset of the data before engaging in reflexive debriefing meetings to compare code application, interrogate discrepancies, and negotiate latent interpretations. They then proceeded to code the remaining dataset and develop initial themes. A third researcher (A-MR) acted as an arbitrator to resolve any discrepancies. This collaborative process refined code definitions, established consensus on semantic versus latent meaning, and directly informed the iterative grouping of subthemes and their deductive integration with the Levesque framework domains (33).

Semantic coding captured participants lived experiences using their own language, while latent coding was utilised to explore the underlying meanings within the data (35, 36). Consistent with reflexive thematic analysis, the interpretive role of the researcher and their interaction with the data was acknowledged (34). Analysis was guided by the exploration of unmet needs, symptom experiences, and quality of life among people with IPF, across individual, societal, cultural, and system levels and integrated with Levesque’s framework (33). Qualitative data was analysed using reflexive thematic analysis (34, 37) until data saturation was reached. Sample size was determined iteratively rather than fixed *a priori*, guided by data saturation, analytical richness, and alignment with the study objectives (34, 35, 38). Recognising that saturation is context-dependent and shaped by researcher interpretation (34, 39), data depth took precedence over quantity. Data saturation was determined collaboratively by CB and A-MB during ongoing coding and reflexive debriefing meetings throughout data collection and was formally agreed upon with A-MR after eighteen interviews were completed. At this point two subsequent interviews yielded no new concept or dimensions of healthcare access, and the established thematic structure demonstrated sufficient conceptual depth to comprehensively address the research question (38).

### 2.6 Rigour and trustworthiness

Methodological transparency was maintained to enhance the rigour and trustworthiness of qualitative findings (40). Rigour was supported through prolonged engagement with the data, regular research team consultations and peer debriefing, rich description, and a comprehensive audit trail. Additionally, the inclusion of a structured interview guide further promoted methodological consistency during data collection. Credibility was enhanced through the researcher’s involvement in conducting, transcribing, and analysing all interviews (41). In addition, all twenty participants (100%) were explicitly offered the opportunity to member check their verbatim interview transcripts to confirm descriptive accuracy. Of these, one participant elected to member check their transcript; this review confirmed the transcripts accuracy and did not result in any modifications, retractions, or additions to the interview data. Confirmability and dependability were strengthened through regular peer review of the research design, data collection, analysis, interpretation, and reporting.

### 2.7 Ethical considerations

The study adhered to the ethical principles of the Declaration of Helsinki (42). Ethical approval was granted by the university ethics committee, Trinity College Dublin, Faculty Research Ethics Committee Ref: 220601 and each of the five hospital ethics committees. Written informed consent was obtained from all participants after they had received information about the study including information concerning their voluntary participation and right to withdraw. Participant information leaflets outlined how data was secured and how confidentiality was maintained throughout all stages of the research.

## 3 Results

### 3.1 Participants

Participants (*N* = 20) were recruited from the prior quantitative phase and interviewed either online (*n* = 10) or in person (*n* = 10) across five hospital sites between February 2024 and April 2024. The characteristics of the sample are outlined in Table 3.

**Table 3.**
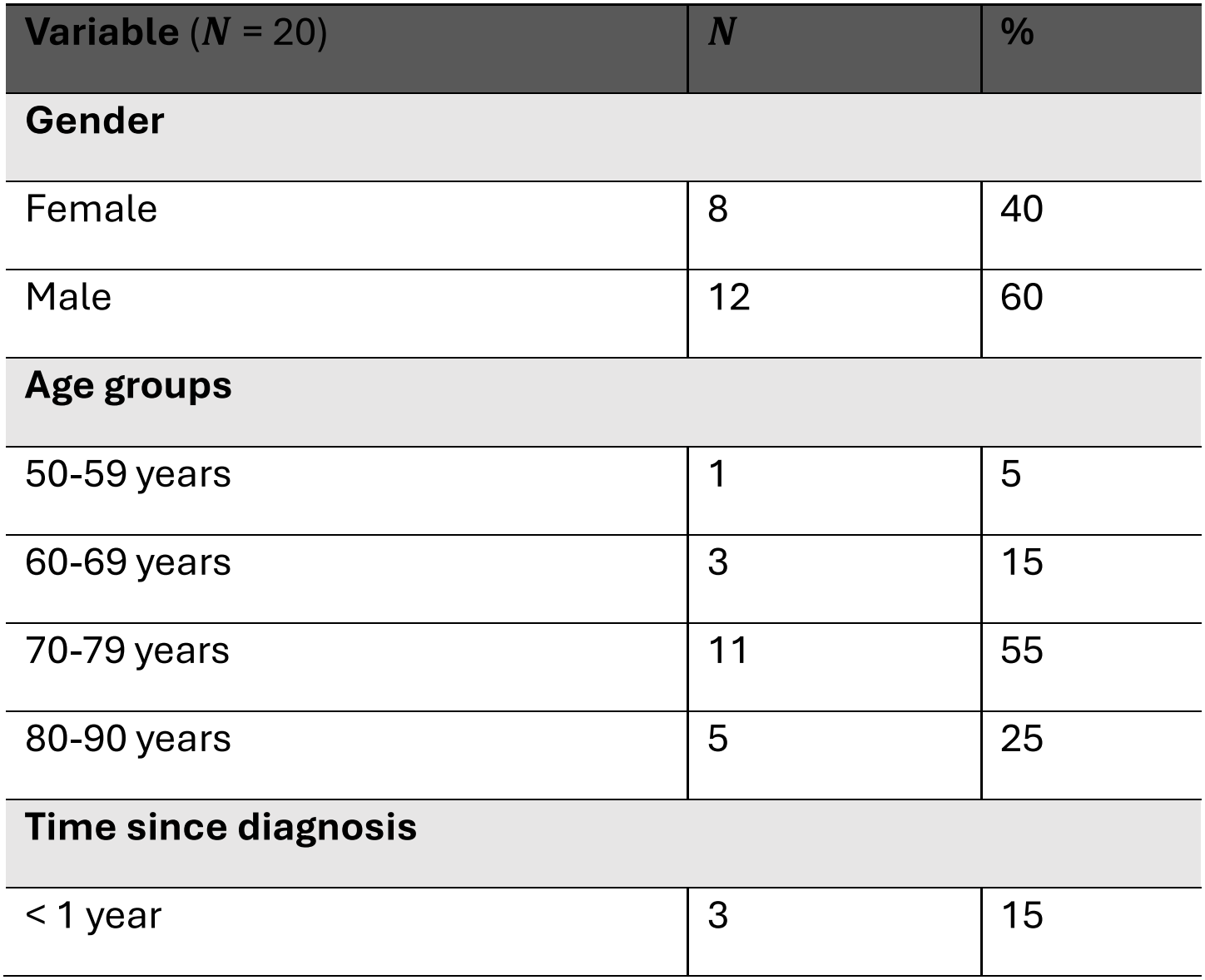
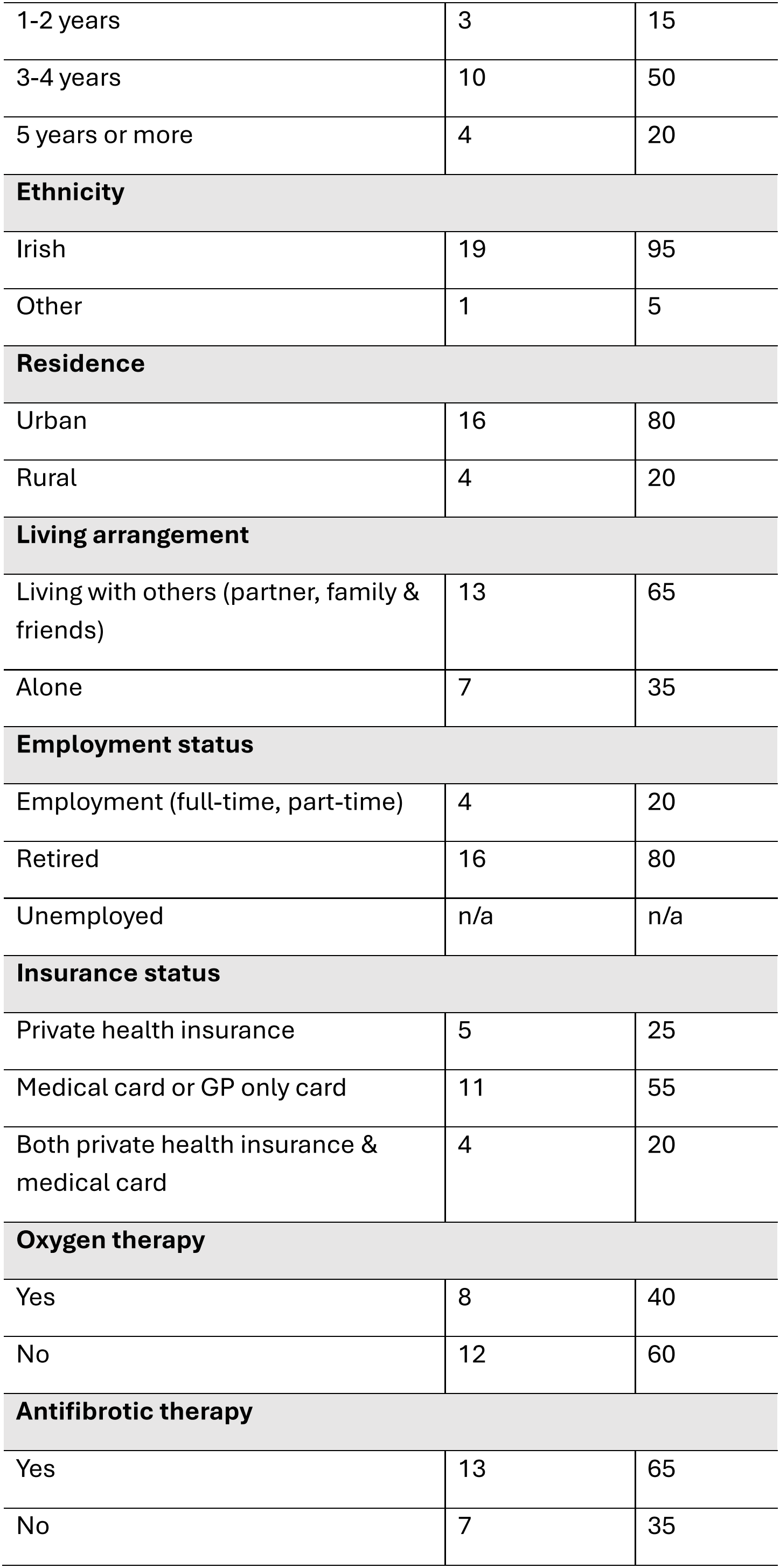
Summary Characteristics of the Interview Sample.

| **Variable** (***N*** = 20) | ***N*** | **%** |
|---|---|---|
| **Gender** |  |  |
| Female | 8 | 40 |
| Male | 12 | 60 |
| **Age groups** |  |  |
| 50-59 years | 1 | 5 |
| 60-69 years | 3 | 15 |
| 70-79 years | 11 | 55 |
| 80-90 years | 5 | 25 |
| **Time since diagnosis** |  |  |
| < 1 year | 3 | 15 |
| 1-2 years | 3 | 15 |
| 3-4 years | 10 | 50 |
| 5 years or more | 4 | 20 |
| **Ethnicity** |  |  |
| Irish | 19 | 95 |
| Other | 1 | 5 |
| **Residence** |  |  |
| Urban | 16 | 80 |
| Rural | 4 | 20 |
| **Living arrangement** |  |  |
| Living with others (partner, family & friends) | 13 | 65 |
| Alone | 7 | 35 |
| **Employment status** |  |  |
| Employment (full-time, part-time) | 4 | 20 |
| Retired | 16 | 80 |
| Unemployed | n/a | n/a |
| **Insurance status** |  |  |
| Private health insurance | 5 | 25 |
| Medical card or GP only card | 11 | 55 |
| Both private health insurance & medical card | 4 | 20 |
| **Oxygen therapy** |  |  |
| Yes | 8 | 40 |
| No | 12 | 60 |
| **Antifibrotic therapy** |  |  |
| Yes | 13 | 65 |
| No | 7 | 35 |

Participants had a mean age of 74 years (range 50–86); 60% were male (*n* = 12) and 40% female (*n* = 8). Half had been diagnosed with IPF within the previous 3–4 years (*n* = 10), while 20% had lived with the condition for more than five years (*n* = 4). Most resided in urban areas (80%, *n* = 16) and were White-Irish (95%, *n* = 19). Antifibrotic medication was prescribed for 65% (*n* = 13) of the group, and 40% (*n* = 8) were receiving oxygen therapy. Many participants had a medical card, or general practitioner visit card (*n* = 11, 55%), while others had private health insurance (*n* = 9, 45%). In Ireland individuals who qualify for a medical card are entitled to access all public healthcare services free at the point of delivery (43). In contrast, individuals who qualify for a General Practitioner (GP) Visit Card, receive more limited coverage, as the card entitles them to free GP services only and does not cover other public healthcare costs (44).

### 3.2 Integrating Levesque’s Healthcare Access Framework

The four qualitative themes and associated subthemes developed during reflexive thematic analysis are presented in Fig 2. Meanwhile their integration with the five domains of Levesque’s framework is detailed in the accompanying narrative and summarised in Fig 3. The framework underpins the presentation of the qualitative findings, offering an overarching lens to interpret the four empirical themes and examine how systemic barriers interact with patient-level abilities.

**Figure 2.**
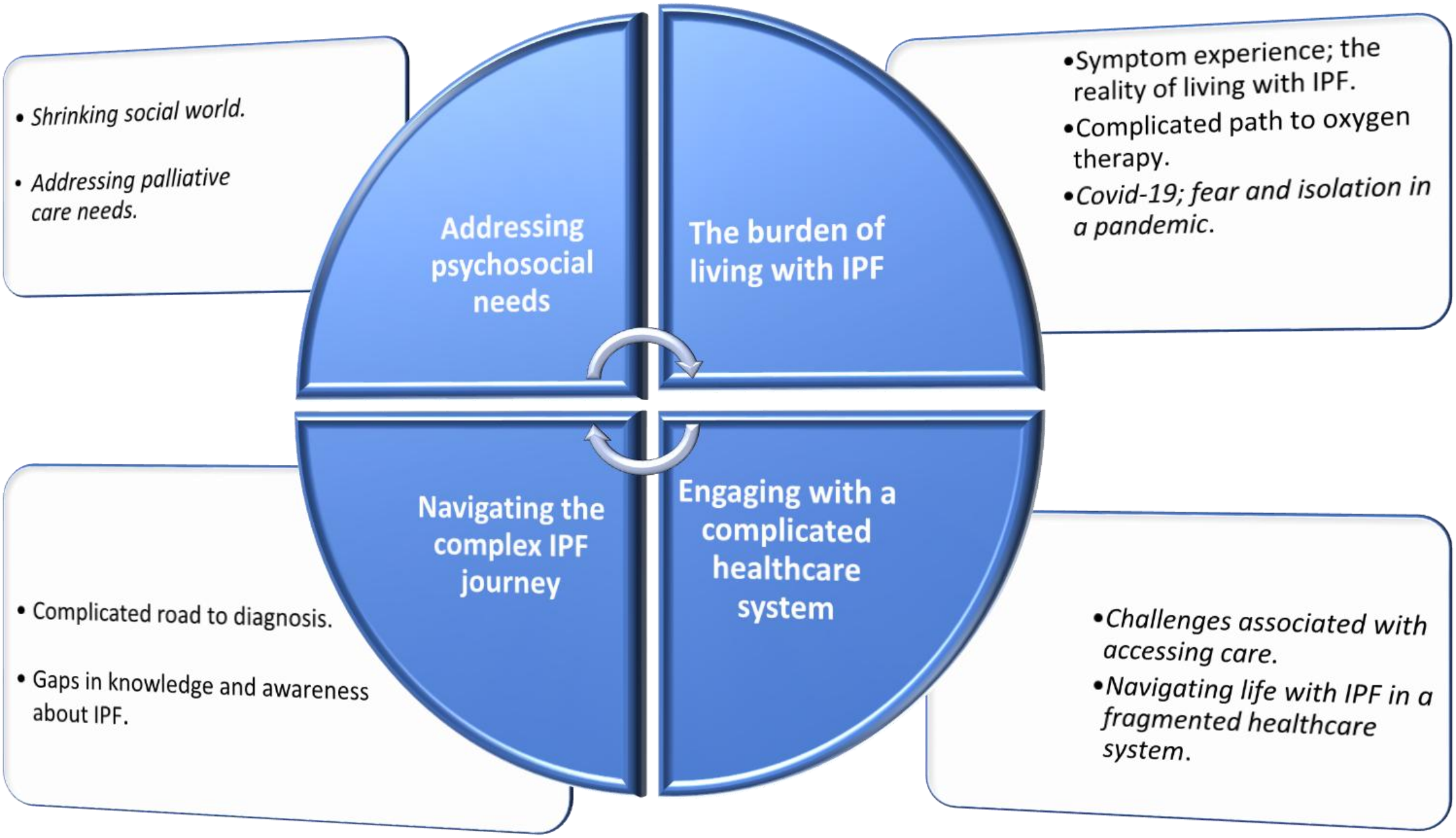
Conceptual Map of Qualitative Data using Reflective Thematic Analysis.

**Figure 3.**
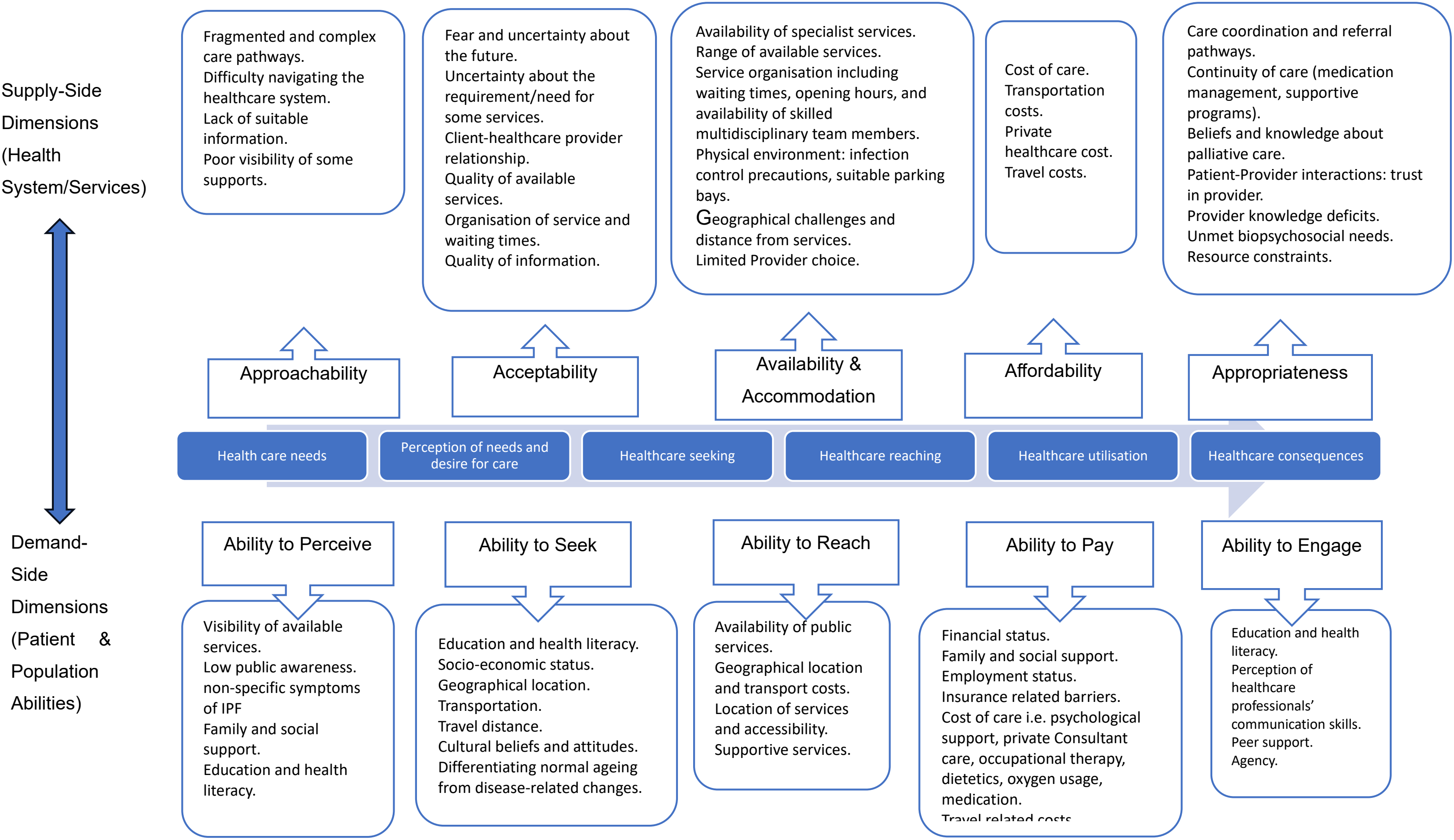
Integrated Findings Using Levesque Healthcare Access Framework (2013)

### 3.3 Interview Themes

Four themes were identified: 1) navigating the complex IPF journey, 2) the burden of living with IPF, 3) addressing psychosocial needs, and 4) engaging with a complicated healthcare system.

### 3.4 Theme One: Navigating the Complex IPF Journey

This theme reflects the challenges participants encountered throughout the diagnostic journey from the onset of symptoms to receiving a diagnosis of IPF. Participants who experienced delays in diagnosis reported significant adverse effects to both their physical and psychological well-being. Furthermore, some participants experienced one or more misdiagnosis during this period, compounding the burden of disease and contributing to a more complex and prolonged diagnostic journey. Through the lens of Levesque’s framework (33), this journey highlights a marked failure of service approachability and a compromised ability to perceive healthcare needs.

#### 3.4.1 Complicated Road to Diagnosis

Over one third of participants reported diagnostic delays (*n* = 7, 35%), characterised by repeated general practitioner visits and often arduous investigations that contributed to frustration and uncertainty. Perceiving a health need was a key driver of healthcare access. However, limited visibility of available services and low public awareness meant that some participants experienced delays in diagnosis, creating additional barriers to timely access to healthcare and the initiation of treatment across all age and gender subgroups.

> “I had been attending the hospital here for maybe fifteen years because the GP thought I had asthma. That went on, until about maybe three years ago, when they did the breathing tests, and the Doctor called me in, and he said, we think you have fibrosis.” (P02, Female, Age 70-79)

Participants described the diagnostic process as emotionally and physically taxing, particularly when investigations yielded inconclusive results.

> “I had to get a procedure where they drilled into my side. They took pieces of my lung in a biopsy. I have to be honest; it was the most painful thing I’ve ever had.” (PO6, Male, Age 60-69)

Prompt and accurate diagnosis is essential in IPF management, enabling earlier access to reach appropriate services and treatment such as pharmacological treatment and supportive interventions such as oxygen therapy, pulmonary rehabilitation, and lung transplantation assessment. Levesque’s (33) dimension of approachability and corresponding ability to perceive a healthcare need is particularly relevant, as the non-specific symptoms of IPF often delayed participants recognition of the disease and limited engagement with primary care services for early assessment.

> “I kept saying I’m tired. And then after a while I was saying why am I so tired all the time. I was finding it hard to breathe as well. I got it checked out, and the doctor said, ‘Yeah, it sounds like menopause symptoms.’” (P17, Female, Age 50-59)

Participants who did not receive a timely and accurate diagnosis through the public healthcare system often sought private specialist care for expert assessment, with six participants (30%) reporting out-of-pocket expenses for private consultations. This reflects Levesque’s (33) domain of affordability and the corresponding ability to pay, as accessing private healthcare imposed a significant financial burden on patients. Diagnostic delays were largely attributed to the complexity of the healthcare system rather than to individual healthcare professionals.

> “After waiting for several tests for some time, I arranged an appointment privately with the consultant, and I had the pulmonary function tests done, and he said it looks to me like IPF. He said idiopathic pulmonary fibrosis.” (P10, Male, Age 70-79)

Additionally, a subset of participants (*n* = 4, 20%) reported experiences of misdiagnosis owing in some cases to the overlap of IPF symptoms with other conditions. Misdiagnosis often led participants down the path of inappropriate treatment regimens such as inhaler therapy further hindering participants ability to engage with appropriate services.

> “Nothing showed up, and at the end of the day we were questioning adult-onset asthma, so I was put on inhalers. At times, if I got a bad dose of the coughing, I’d be overdoing on the inhalers [laughing].” (P12, Male, Age 70-79)

#### 3.4.2 Gaps in Knowledge and Awareness about IPF

Following diagnosis, over one-third of participants (*n* = 7, 35%) reported dissatisfaction with how information about IPF and its progression was communicated. Many described the experience as distressing, citing a lack of empathy and sensitivity from some healthcare professionals, which served to compound the emotional burden of diagnosis. Applying Levesque’s healthcare access framework (33), this section focuses on appropriateness and ability to engage with healthcare services influenced by factors such as trust and empathetic communication.

> “I think it was just the initial appointment and the way it was said to me. I didn’t think it was the right way to say it. I mean, it was just very blunt, and it was just totally unexpected.” (P18, Female, Age 60-69)

> “I left the hospital after getting a diagnosis, but nobody fully explained it; they couldn’t tell me how bad it was, and I was wondering if I would get better.” (P04, Female, Age 70-79)

Many participants (*n* = 10, 50%) were unfamiliar with IPF before diagnosis and reported feeling shocked, confused, and poorly informed about the disease. Limited public awareness of IPF can hinder recognition of symptoms and delay help-seeking, particularly when early symptoms are vague or non-specific. Participants’ perceived information provided at diagnosis as either insufficient or overwhelming which often prompted them to seek information online.

> “Everybody goes to Google, and that’s our biggest downfall. And then you read the prognosis and you go, ’Oh my God, like, so this is it.’ And the next thing is, you have yourself dead and buried because you think you’re going to die next week. You’re pretty much left on your own, it is a rare disease, and it’s like, well, where do you turn from there, that really was the biggest issue.” (P16, Female, Age 60-69).

Many participants described as frustrating the lack of public awareness about IPF and often felt poorly informed about the seriousness of the condition by healthcare professionals (*n* = 10, 50%). The lack of IPF awareness identified in this study extended beyond patients and their families to general practitioners, highlighting the need to improve recognition of the early signs of IPF.

> “Ah, nobody knew, my family didn’t know, I mean, I never heard of IPF, and none of my colleagues ever heard of it, and there’s only some people I would tell. All I ever get off people is look at you, you look gorgeous, you’d never think there was anything wrong with you.” (P17, Female, Age 50-59)

### 3.5 Theme Two: The Burden of Living with IPF

Participants described their experience of adjusting to a “new normal” and the challenges of living with IPF, including barriers and facilitators to accessing healthcare for symptom management and treatment-related side effects. Participants who required oxygen therapy described a complicated path to accessing this necessary resource coupled with significant personal adjustments to life with oxygen therapy.

Additionally, participants described the difficulties they experienced during heightened restrictions related to the COVID-19 pandemic. This theme captures the debilitating physical and functional toll that IPF has on individuals and their families which directly impacts participants ability to reach and accept care.

#### 3.5.1 Symptom Experience; the Reality of Living with IPF

Participants reported that IPF symptoms and medication side effects contributed to unmet healthcare needs and reduced quality of life. Breathlessness, cough, and fatigue were the most common symptoms. Breathlessness limited daily activities and social participation, often worsening over time. Persistent cough also had substantial physical and emotional effects, disrupting sleep, causing exhaustion, and impairing social interactions. Applying Levesque’s framework (33) highlights the acceptability dimension of access, emphasising how individuals interpret and respond to ongoing symptoms, shaped by personal beliefs, cultural expectations, experience with healthcare, and perceived severity. When symptoms are viewed as a normal part of ageing or considered insufficiently severe, help-seeking may be delayed.

> “And like some nights I would sleep great and other nights I would sleep badly. I might sleep for three hours and that’s it; I don’t sleep any more than that.” (P02, Female, Age 70-79)

> “My appetite is gone, which was a good thing; I tended to eat too much. But the girls said at the beginning that you will lose your appetite when you take this medication but make sure to eat. They didn’t tell me what to eat, though. So yes, some advice would have been helpful at that stage.” (P12, Male, Age 70-79)

Participants often described feelings of shame, discomfort, and embarrassment related to visible symptoms such as coughing and dyspnoea. Additionally, the unpredictability of sleep quality and duration was a significant source of distress for over one third of participants (*n* = 7, 35%), as too were reported medication side effects, including nausea, diarrhoea, and vomiting (*n* = 6, 30%). Medication side effects sometimes affected treatment adherence, and difficulties managing these impacts, further highlighting additional unmet healthcare needs.

> “Eventually I agree to go on medication, and I stuck it out for a year, and it nearly killed me. I mean, I just had the worst side effects.” (P16, Female, Age 60-69)

> “If I meet somebody and I’m breathless, and they stop to talk to me, I’m embarrassed. I find that very embarrassing. You don’t want to say to them, ‘I have IPF,’ because people don’t know a thing about it. There’s a total lack of understanding. I mean, I never heard of it, so for that reason, you don’t tell people about it.” (P02, Female, Age 70-79)

#### 3.5.2 Navigating the Complicated Path to Oxygen Therapy

Eight participants (40%) who were currently prescribed oxygen therapy took part in the semi-structured interviews. The initiation of oxygen therapy was often perceived as a sign of health decline, evoking a negative response, feelings of powerlessness and heightened anxiety, marking a significant milestone in the IPF journey. Oxygen therapy had significant implications for social connections due to the visibility of the equipment and difficulties in mobilising with oxygen therapy. Participants reported needing to adapt to its use, with three quarters (*n* = 6) of those prescribed oxygen therapy (*N* = 8) experiencing social stigma and encountering difficulties with mobility while using the equipment.

> “I didn’t want to be publicly identified as an invalid. I would have been very conscious of how I presented myself to the world. And that was my own personal struggle.” (P01, Female, Age 80-89)

> “I have three things I would prefer: God takes me, I don’t want to be with a box of oxygen. I just don’t feel that that’s me, or a lung transplant. That’s it, like God take me or a lung transplant, one or the other.” (P06, Male, Age 60-69)

A prominent concern was the lack of support associated with initiation of oxygen therapy representing another worry for participants and their families.

> “But there’s nobody following up with you to check that you’re on the right amount of oxygen and it’s critical.” (P16, Female, Age 60-69)

#### 3.5.3 COVID-19; Fear and Isolation in a Pandemic

Participants described how the COVID-19 pandemic restrictions had significantly affected their psychological and physical wellbeing, culminating in worsening conditioning and functional ability. Levesque’s approachability and appropriateness domains (33) highlight how the pandemic reduced participants’ ability to perceive and engage with healthcare services. Many experienced greater difficulties obtaining care during restrictions, particularly due to limited access to general practitioner appointments and pulmonary rehabilitation classes (*n* = 12, 60%). Consistent with Levesque’s framework (33), concerns about risks associated with contracting an infection reduced the acceptability of services and limited participants’ ability to seek support, particularly in-person supports.

“Actually, it would frighten me to come into hospital and catch covid, it’s so crowded.” (P07, Male, Age 70-79)

> “COVID definitely [affected me] because I was nervous about going out, so I stopped. I didn’t even go to Mass, which I always attended, and I didn’t see people. You become a recluse. It was hard… [gets upset]. I didn’t know what was ahead if I got COVID.” (P02, Female, Age 70-79)

Although availability and quality of online or telehealth options varied, participants generally reported this form of support as hugely helpful in bridging the gap between in-person care and remote access.

> “There is nothing really you know around where I live of any supports, so I think it’s fantastic for people to go online, you could do your exercises, you can do your yoga, you can do your singing, and I think it’s a great help.” (P14, Female, Age 70-79)

Some participants accounts illustrated how routine COVID-19 restrictions left them navigating illness largely alone, with telephone-based care replacing in-person support. Prolonged confinement to a single room in their homes, highlights the physical and emotional isolation experienced by many during recovery.

> “But anyway, I had COVID. So, of course, the GP [general practitioner] wouldn’t see me, so then when I rang the nurse who prescribed whatever I had to be on, she said, ‘isolate, stay in your room’. I was in my room for three weeks.” (P02, Female, Age 70-79)

### 3.6 Theme Three: Addressing Psychosocial Needs

Participants described significant psychological and social adjustment following an IPF diagnosis, underscored by shock, fear, and uncertainty about the future. An IPF diagnosis represented a profound life change requiring adaptation to a *“new normal”* shaped by the progressive and irreversible nature of the disease. Symptoms such as fatigue and reduced energy levels frequently limited participants’ ability to engage in social activities, adversely affecting relationships with family members and partners.

#### 3.6.1 Shrinking Social World

The uncertainty of living with IPF adversely affected psychological well-being, highlighting gaps in the availability of mental health services to address these concerns. Persistent fatigue and low energy hindered participants’ ability to socialise, placing a strain on their personal relationships and often generating heightened frustration among partners and family members.

> “I’m sure it must be frustrating for her [wife], now we can’t do a lot of things, you know, that you would want to do, she would want to do. I say to her I’m sorry, but I don’t feel like going here or there.” (P12, Male, Age 70-79)

Furthermore, family dynamics were frequently disrupted by participants’ shifting roles, and their recurring inability to participate in social activities. Others reported a decline in social connections stemming from the visibility of physical symptoms, which frequently led to feelings of frustration, isolation, stigma, and loss of independence.

> “I’m able to drive and go to the supermarket on my own. They [daughters] used to come with me, and I said this is getting too much, because I feel I’m giving up my independence. I said I can go and get a trolley and lean on the trolley.” (P02, Female, Age 70-79).

> “I find it difficult to talk to my family about it you know.” (P16 Female Age 60-69)

Additionally, side effects from medication experienced by some participants led to further social isolation and disconnection from friends and family.

> “In certain situations, it would be embarrassing to be seen coughing, particularly these days when people are worried about flu and covid and that. And you start coughing and somebody is thinking he shouldn’t be here.” (P08, Male, Age 70-79)

> “I had lost weight and then I experienced severe diarrhoea and you felt you couldn’t go anywhere because you didn’t know when it was going to happen. I couldn’t go anywhere and the frustration that you must take medication to help your symptoms, but the effect that was having on you was just inhibiting your whole life. I couldn’t go anywhere; it was very depressing.” (P18, Female, Age 60-69)

National peer support groups were frequently described as helpful, providing opportunities to share ones lived experience and gain peer support. The varied support provided by patient support organisations such as the Irish Lung Fibrosis Association (ILFA) was highly valued, particularly peer support, online exercise programmes, and educational resources.

> “Nobody told me about ILFA [Irish Lung Fibrosis Association], I discovered it. I got involved with their presentations and a lot of their information and found that it was excellent.” (P10, Male, Age 70-79).

However, many participants in this study reported being unaware of these services due to inadequate signposting from healthcare professionals.

> “I never heard of ILFA [Irish Lung Fibrosis Association], but it would be of interest to me.” (P03, Male, Age 80-89)

Additionally, participants expressed mixed views on the acceptability of peer support often hindering their ability to seek these services. Some viewed peer support as beneficial for managing their condition, while others were reluctant to engage due to concerns about encountering people in poorer health, which they found confronting.

> “Sitting around listening to each other now that we’ve lost our quality of life and are a shadow of our former selves, I’m not sure I would want to be a part of that.” (P01, Female, Age 80-89)

Participants adopted a range of coping strategies to manage the psychological impact of IPF. Common approaches included physical activity, yoga, and everyday tasks such as grocery shopping, which helped reduce negative thoughts and maintain a sense of normality. Some participants also drew on spirituality or religion to cope with the uncertainty associated with the disease. Physical activity was perceived as beneficial for both physical health and psychological well-being, while others turned to patient support organisations for peer support.

> “You are reading about IPF online, and people are talking about depression and how IPF can seriously affect people’s lives and lifestyle, so I felt that the one thing I could do for myself was to stay as fit as I could for as long as I could.” (P19, Male, Age 70-79)

> “There’s a huge lack of psychological support for people with IPF, you know, and I’ve seen so many people struggling with this, and myself included, from time to time. It’s one day at a time, you know.” (P16, Female, Age 60-69)

#### 3.6.2 Addressing Palliative Care Needs

Participants described persistent worry about future care needs a finding that was particularly pronounced among those living alone. Time constraints in outpatient consultations contributed to insufficient discussion of end-of-life concerns, leading some participants to seek information online. Levesque’s (33) concept of acceptability highlights the limited uptake of palliative care in this study. Misconceptions among some participants that palliative care support is only relevant at the end-of-life, combined with uncertainty among healthcare professionals regarding referral timing, reduced its acceptability and use. Worry about disease progression, particularly worsening breathlessness, was common, with over one-third (*n* = 7) expressing a fear of experiencing a painful death.

> “I remember thinking my biggest fear was that I would suffocate, and I wondered if I was going to die gasping. I thought, I’m going to suffocate to death, that’s my biggest fear, to die struggling for breath.” (P17, Female, Age 50-59)

Participants overwhelmingly expressed a desire for a dignified death (*n* = 16, 80%). Assisted dying also emerged spontaneously during interviews, with a small number of participants expressing interest in this option as a means of achieving a dignified death.

> “I think I’d be in Switzerland or away, I’d rather leave this world with dignity, and that’s it. That’s probably selfish of me to say that, but that’s the way I feel.” (P06, Male, Age 60-69)

> “I suppose the biggest worry is how quickly it will progress; how much care are you going to need, how you are going to manage it, because I live on my own, and of course, obviously you’re worried about dying as well ….” (P14, Female, Age 70-79)

### 3.7 Theme Four: Engaging with a Complicated Healthcare System

This theme examines the structural, financial, and multidisciplinary hurdles encountered when interacting with secondary and tertiary healthcare systems directly reflecting Levesque’s dimensions of affordability, appropriateness, and the ability to pay and engage (33). Participants with IPF described complex care needs, but reported limited availability and access to key supports, including pulmonary rehabilitation, palliative care, psychology, dietetics, occupational therapy and clinical trials.

Difficulties accessing General Practitioner (GP) services, particularly limited appointment availability, further hindered care coordination and responsiveness to patient preferences. Participants also highlighted the substantial burden of living with IPF, including financial strain and barriers to accessing affordable healthcare.

Participants described considerable heterogeneity in the provision, availability, and accommodation of healthcare supports, contributing to inequitable access to care that adequately reflects patient preferences and addresses their healthcare needs.

#### 3.7.1 Challenges Associated with Accessing Care

As IPF progressed, participants described increasing reliance on complex healthcare systems and support services. However widespread regional heterogeneity, poor accessibility, and limited resource availability frequently obstructed care, leaving many health needs unmet. Affordability emerged as a critical barrier, with almost half (*n* = 9) relying on private health insurance to bypass gaps in public services, underscoring inequities in the ability to pay (33).

> “I’d be afraid to let the private health insurance go.” (P04, Female, Age 70-79)

> “I do feel health insurance is very important, it’s very expensive, and we know that, but you know, if you have private health insurance, you have your peace of mind set at ease. I’m very aware that there are a lot of people who, unfortunately, can’t afford private health insurance.” (P14, Female, Age 70-79)

Participants noted that financial concerns strongly influenced their ability to seek and engage with care. In primary care, delayed GP appointments and poor continuity of care, often forced participants to see different doctors, and repeatedly recount their medical history, leading to frustration, uncertainty, and a sense of fragmented care.

> “You don’t have one-to-one with the GP [general practitioner], that used to be available. When you are in the system, you wouldn’t necessarily see the same GP twice. They are doing their best, but we could do with more access.” (P05, Male, Age 70-79)

Financial strain was further compounded by ongoing out-of-pocket expenses, particularly for those no longer working. These included costs related to counselling, medication, travel with oxygen, increased electricity use, and private healthcare appointments, frequent GP visits, and diagnostic investigations, and routine monitoring services, such as phlebotomy. These out-of-pocket expenses contributed to a sense of inadequate financial support particularly when access to government supports was limited or not available. Additionally, over one-third of participants (*n* = 7, 35%) noted a lack of mental health services in their treatment centres, leading some to seek private care, highlighting a significant unmet need.

> “I think psychological services are critical for many of us, you know. I’ll turn around next week; I’m going to have to start paying out seventy-five euro a week for the next couple of weeks for therapy. I mean, it’s a lot of money when you’re paying out all the other stuff as well, but it’s crucial.” (P16, Female, Age 60-69)

Applying Levesque’s framework (33), particularly the availability and accommodation domain to this study identified several infrastructural barriers to accessing healthcare. These included inaccessible hospital buildings, limited space for social distancing, a lack of suitable hospital and emergency department isolation rooms, inadequate parking facilities, and associated parking costs. Collectively, these barriers increased the burden of IPF and created additional challenges for participants in accessing essential healthcare services and supports.

> “I think that there should be more back-up, such as a medical card and things like that, because it’s a terminal illness. I mean, you don’t recover from it.” (P18, Female, Age 60-69)

Additionally, participants living furthest from their healthcare centre experienced greater challenges in accessing care, particularly where public transport was limited. High travel-related costs, including parking charges further compounded these barriers and negatively affected timely healthcare access.

> “And then there are parking charges, which can really add up.” (P03, Male, Age 80-89)

Participants frequently reported dissatisfaction with gaps in referral pathways to key services, including psychology, pulmonary rehabilitation, dietetics, lung transplantation assessment, and palliative care. Consequently, many were required to arrange referrals themselves, adding to the burden of navigating a complex healthcare system.

> “I would have liked a referral to a dietician. I think psychological services are critical for many of us. Another service that would have benefited me is occupational therapy, to organise things that will make our lives a bit easier.” (P16, Female, Age 60-69)

> “But you still feel there isn’t the support you need; the nurse is great, but there’s only so much she can do. There’s a long waiting list for pulmonary rehabilitation classes, and I was lucky enough to get in on time. I do feel sorry for people waiting to get into those classes” (P09, Male, Age 70-79)

Some participants were hesitant to contact staff and add to their workload, while others feared being viewed as a nuisance. However, these worries about inconveniencing staff stemmed from a broader concern that healthcare teams, especially nursing staff, were often understaffed and ‘run off their feet’.

> “I try not to burden the nurse because I know she’s very busy. I know she’s there; I don’t want to bother her because I know she’s busy.” (P07, Male, Age 70-79)

While participants identified key supports offered by ILFA, such as peer support, online exercise classes, and educational resources delivered through patient conferences and workshops, communication gaps limited their reach, with many patients reporting a lack of awareness regarding these services. Additionally, participants reported a steep learning curve as they turned to online resources for reliable, current disease information, and healthcare support. This highlights the critical need to support patients in navigating digital healthcare services and online platforms.

> “I started doing their pulmonary rehab [pulmonary rehabilitation] class twice a week on Zoom with ILFA [Irish Lung Fibrosis Association], and they were great.” (P10, Male, Age 70-79)

## 4 Discussion

This multi-centre qualitative study explored the unmet needs, symptom experiences, and quality of life experienced by individuals diagnosed with IPF across Ireland interpreted though the Levesque Healthcare Access Framework (33). Patients’ unmet needs span across physical, psychological, social and supportive domains. As the global incidence and prevalence of IPF rise (31, 32), applying Levesque’s framework to a rare, progressive disease advances understanding of how supply side health system dimensions interact with demand side patient capacities across the disease trajectory.

The findings from this study revealed that participants experienced prolonged and challenging diagnostic journeys, that delayed treatment and negatively affected both physical and psychological well-being, mirroring research across the United States and Europe (45–47). Hoyer et al. (46) for example reported a median diagnostic delay of more than two years (IQR 0.9–5.0). Reducing diagnostic delays necessitates targeted medical education on IPF recognition and public awareness campaigns (18, 48, 49).

Consistent with previous research (50–53), half of the participants (*n* = 10) had no prior knowledge of IPF at diagnosis. Within Levesque’s dimensions of approachability and ability to perceive, low public awareness, and fragmented diagnostic information left many participants feeling unprepared and ill-informed to fully understand the full severity of their condition. Aiello et al.’s (18) review highlights that limited familiarity with early interstitial lung disease (ILD) among general practitioners contributes to diagnostic delays (18).

Low public awareness resulted in some participants in this study not fully comprehending the seriousness of their diagnosis a finding that is mirrored in several other studies across the United States and Europe (52–54). Additionally poor awareness of IPF, fuelled social stigma, causing participants to withdraw from relationships and public spaces to avoid embarrassment from visible indicators of their disease, such as persistent coughing and supplemental oxygen use (51, 54–56).

Improving public awareness about IPF is viewed as a critical issue and is highlighted in several IPF patient charters (28, 57) which outline the critical need for improved, clear, and concise information about IPF, with a goal to improve awareness.

Crucially, when formal education lacked approachability (e.g., limited visibility or clear signposting) and accommodation, participants turned to online resources to bridge knowledge gaps, despite concerns regarding the reliability and accuracy of online material with similar findings reported by Russell et al. (51). Paradoxically independent online searches supported autonomy through self-directed information retrieval (51, 58). However, Levesque’s domain of acceptability and ability to seek engagement, depended heavily on psychological readiness. Rather than relying on unguided internet searches, patients need dedicated consultation time to deliver accurate, compassionate information at diagnosis and key touchpoints (e.g., initiation of supplementary oxygen and advance care planning). Specialist ILD centres should implement standardised, timely information packages coupled with reliable online resources (51, 59).

Our study found that patients hold myriad end-of-life concerns, including fears of a painful or undignified death. Embedding concurrent palliative care earlier within IPF pathways may normalise these conversations and alleviate end-of-life anxiety distress (60, 61). Furthermore, this study highlights under-addressed symptom management gaps, such as a pervasive lack of tailored dietary advice and nutritional support despite widespread gastrointestinal side effects from some pharmacological therapies (nausea and weight loss), with more than two-thirds of interview participants reporting significant weight reduction, mirrored in Russell and colleagues (51) study. Additionally, disrupted sleep quality and duration, presented further challenges for many participants driving heightened psychological distress. These findings build upon emerging evidence linking poor sleep quality and duration to anxiety and reduced quality of life (62)

Our data capture the evolving role of patient support organisations and digital health delivery including virtual pulmonary rehabilitation programmes, mirroring evaluations by O’Shea et al. (63) where patients reported a positive experience after engaging with a virtual pulmonary rehabilitation programme. Visible symptoms and disease manifestations were frequently associated with feelings of social stigma, leading some individuals to withdraw from social activities and relationships to avoid embarrassment resulting in social isolation for two thirds of participants in this study (*n* = 14). These findings are consistent with other studies that highlight patient’s experience of isolation (51, 54, 55).

Structural, economic, and geographical disparities between centralised ILD centres and regional centres undermined service availability and accommodation. Breathlessness, fatigue, and inadequate parking further restricted participants’ ability to reach routine outpatient appointments and supportive services such as pulmonary rehabilitation, findings corroborated by international research (50, 64, 65).These challenges compounded financial barriers within Levesque’s affordability and ability to pay domains (33). Specifically, disparities in private health insurance fuelled a two-tiered system with varied access to timely diagnosis, while out-of-pocket expenses spanning hospitalisation, travel costs, parking fees, medication costs, oxygen therapy and home modifications intersected with illness related job loss and reduced household income (66). Synthesising these barriers extends international literature beyond unidimensional models, demonstrating how systemic inequities and individual disease burden mutually reinforce disparities in care.

Findings from this study highlight the ongoing need for lifestyle guidance and support to manage medication side effects, including nausea, diarrhoea, and weight loss. These findings provide evidence of the necessity for multidisciplinary support for patients with IPF especially ILD specialist nurses to help patients manage their symptoms and medication side effects (54, 67), and to support patients’ autonomy (68). Although ILD specialist nurses are central to coordinating care (54, 69, 70), participants often hesitated to contact them for fear of adding to their heavy workload. Resourcing dedicated ILD nurses along with allied healthcare professionals such as dieticians to manage medication induced weight loss (69), and clinical psychologists and counsellors, is therefore essential to support both patients and caregivers across the disease trajectory (71). Challenges within primary care were also commonly reported, such as delays in securing a general practitioner appointment with many participants having to see different doctors and repeatedly explain their medical history resulting in poor continuity of care. These experiences often led to frustration, uncertainty, and a sense of fragmented care.

These qualitative findings highlight ongoing gaps in care for people with IPF, including diagnostic delays, fragmented care pathways, and inequitable access to specialist services despite national and international recommendations.

### 4.1 Implications for clinical practice

Guided by Levesque’s Framework (33), these findings point to targeted clinical and policy reform. Reducing diagnostic delays requires improved medical education on IPF recognition, dedicated imaging pathways, and public awareness campaigns (48, 49).

While existing literature largely focuses on hospital-based care (16, 28, 72), investing in healthcare systems should integrate e-health tools, telehealth, and community centred or virtual pulmonary rehabilitation into standardised IPF pathways, while explicitly addressing digital literacy and accessibility barriers among older populations which could overcome geographic and travel burdens. To strengthen holistic care formal partnerships with patient support organisations should also be established to co-design responsive services and structured peer support networks (73).

Finally, policymakers must address geographic and socioeconomic inequities by expanding eligibility for clinical trials and lung transplantation (73). Alleviating financial burden requires targeted policy reforms, including subsidies for antifibrotic medications, for which some patients still pay out-of-pocket through monthly medication fees, supplemental oxygen, and associated electricity costs, along with travel and hospital parking waivers, and streamlined welfare and disability (74, 75).

### 4.2 Study strengths and limitations

Key strengths of this study include the integration of public and patient involvement (PPI) in developing the interview guide, ensuring that the research remained patient-centred and aligned with patient and family carer priorities. Recruitment from five specialist interstitial lung disease hospitals, enhanced geographical and demographic diversity, addressing limited representation of Irish patients in previous international research. Maximum variation sampling captured a broad range of experiences across the disease trajectory, while the use of local gatekeepers facilitated recruitment of this hard-to-reach population. Finally applying Levesque’s framework (33) enabled a comprehensive examination of healthcare access, with findings that have implications for clinical practice and health policy.

Limitations to this study included a recruitment strategy that did not capture information on individuals who declined participation or their reasons for doing so. Additionally, although maximum variation sampling was used from the earlier phase one quantitative cohort (*N* = 237) to minimise selection bias, the sample was predominantly living with family, and 95% White Irish. While this reflects the relative demographic homogeneity of Ireland’s population, it limits the external validity and transferability of our findings, warranting future research in more diverse multi-ethnic cohorts.

Additionally, as 80% of the qualitative sample resided in urban areas, transferability to rural populations may be limited particularly regarding distinct rural barriers such as greater travel distances to specialist ILD centres and reduced local availability of services such as pulmonary rehabilitation. The qualitative sample recruited for semi-structured interviews included a limited proportion of participants prescribed oxygen therapy. Because the initiation of oxygen therapy indicates advanced physiological decline and disease progression, having 40% of participants on oxygen and 60% not receiving it means our sample may underrepresent the lived experiences of individuals using supplementary oxygen.

Participants were recruited exclusively from specialist tertiary ILD outpatient clinics, meaning all had successfully navigated the healthcare system to access specialised care. Consequently, our findings may not be transferable to individuals managed solely in non-specialist community hospitals, or to those who remain undiagnosed. Finally, this study did not include informal caregivers, focusing exclusively on individuals living with IPF. Current literature outlines the important role caregivers play in helping patients with IPF navigate healthcare services and manage daily symptoms. Excluding them from this study represents a limitation, as it omits their unique perspectives.

## 5 Conclusion

Applying Levesque’s Framework (33) enabled a comprehensive assessment of the barriers and facilitators shaping healthcare access for people with IPF. Collectively these findings expose significant unmet needs and underscore the urgency of targeted research to address access inequities. Given current fragmentation and heterogeneity in care delivery, strengthening multidisciplinary provision across tertiary hospitals and integrated community-based settings is critical. This necessitates a paradigm shift from acute hospital, biomedical care toward an integrated biopsychosocial model that addresses the broader social determinants of health. Future research and clinical focus should prioritise equitable access, bespoke support tailored to patient’s needs, and integrated, multidisciplinary models incorporating telehealth, enhanced peer support, and social prescribing to improve outcomes and optimise quality of life aligned with patient preferences.

## Authors Contributions

CB and A-MB led the conceptualisation, design, and development of this study. CB was responsible for data collection, and the qualitative analysis and write-up. A-MB supervised the project and critically revised the manuscript. A-MR critically reviewed the manuscript. All authors reviewed and approved the final version of the manuscript.

## Competing interests

None declared.

## Data Availability

All data produced in the present study are available upon reasonable request to the authors
All data produced in the present work are contained in the manuscript

## Acknowledgement Section

The authors gratefully acknowledge the participation of all the patients, their families and the healthcare professionals at participating hospital sites. With special thanks to the participants of the Irish Lung Fibrosis Association PPI group.

## Abbreviations

IPF: Idiopathic Pulmonary Fibrosis
ILD: Interstitial Lung Disease
GP: General Practitioner

## Notes

### Competing Interest Statement

The authors have declared no competing interest.

### Author Declarations

Ethical approval was granted by the university ethics committee, Trinity College Dublin, Faculty Research Ethics Committee Ref: 220601 and each of the five hospital ethics committees.

### Funding

- Taighde Éireann – Research Ireland: GOIPG/2022/56

